# Clinical Outcomes Across CTO Management Trajectories: Insights from the K-CTO Nationwide Registry 2.0

**DOI:** 10.64898/2026.12.06.26369803

**Authors:** Hyungdon Kook, Yonggu Lee, Jung Joon Cha, Chang-Hwan Yoon, Seung-Woon Rha, Seung-Jun Lee, Jae Young Cho, Jung-Kyu Han, Jung-Hee Lee, Byung Hee Hwang, Kyu Cheol Oh, Hoyoun Won, Sanghoon Shin, Kyu-Sup Lee, Hyuck-Jun Yoon, Byeong-Keuk Kim, Cheol Woong Yu, Jon Suh

## Abstract

**Background:** The prognosis of patients with successful, unsuccessful, or no attempted chronic total occlusion (CTO) percutaneous coronary intervention (PCI) is difficult to compare because treatment pathways reflect clinical selection and repeat revascularization is partly physician directed.

**Methods:** Among 8,785 patients at 34 Korean centers (2014–2023), 5,678 at 33 centers had complete modeled covariates and valid follow-up dates. Outcomes were compared using multinomial inverse probability of treatment weighting and center-clustered Cox models. The primary outcome was major adverse cardiac and cerebrovascular events (MACCE: all-cause death, myocardial infarction [MI], or stroke).

**Results:** Among 3,755 patients with successful PCI, 802 with unsuccessful PCI, and 1,121 with no attempt, 660 had MACCE. Successful PCI was associated with lower MACCE hazard than no attempt (hazard ratio [HR], 0.70 [95% confidence interval (CI), 0.51–0.96]) or unsuccessful PCI (HR, 0.70 [95% CI, 0.49–0.99]). The estimate for unsuccessful PCI versus no attempt was imprecise (HR, 1.01 [95% CI, 0.59–1.73]). Successful PCI was also associated with lower hazards of death or MI (HR, 0.63 [95% CI, 0.44–0.91]) and of MACCE or major bleeding (HR, 0.69 [95% CI, 0.49–0.96]) than no attempt. Among individual components, the association was clearest for all-cause death. In a post hoc negative-control analysis, noncardiovascular mortality was lower after successful versus unsuccessful PCI (HR, 0.64 [95% CI, 0.46–0.90]).

**Conclusions:** In the weighted registry cohort, successful CTO PCI was associated with lower MACCE hazard than either other observed pathway. The negative-control finding raises concern for residual selection. These comparisons neither establish a causal benefit of PCI nor demonstrate equivalence of unsuccessful and no attempted PCI.

**WHAT IS KNOWN / WHAT THE STUDY ADDS:** *What Is Known:*

- In selected patients, randomized CTO trials have found improvements in angina or quality of life without consistently showing reductions in death or MI.
- Observed procedural success depends on patient selection, anatomy, and procedural execution.

*What the Study Adds:*

- In the weighted registry cohort, successful CTO PCI was associated with lower MACCE than either other pathway.
- Estimates for unsuccessful PCI versus no CTO PCI attempt were imprecise. Lower noncardiovascular mortality after successful versus unsuccessful PCI raises concern for residual selection.

## Introduction

Symptoms, myocardial territory, anatomy, comorbidities, and patient preference influence whether coronary chronic total occlusion (CTO) is treated by percutaneous coronary intervention (PCI).^1,2^ Dedicated devices, imaging, and crossing techniques have improved procedural success in experienced centers.^3–7^

Randomized trials show symptomatic benefit in selected patients but no consistent reduction in death or myocardial infarction (MI).^8–15^ Registries report favorable hard clinical outcomes after successful PCI,^16–21^ but achieved success is a post-treatment outcome and cannot be interpreted as a randomized exposure.^22^

We compared clinical outcomes across successful CTO PCI, unsuccessful CTO PCI, and no CTO PCI attempt in the nationwide K-CTO Registry 2.0.^23^

## Methods

### Study design and patient population

This retrospective cohort included patients diagnosed with at least one CTO in 2014–2023 at 34 Korean centers. Registry eligibility has been reported.^23^ Registry exclusions included age <20 years, active malignancy or terminal illness, planned cardiac surgery for another diagnosis, and PCI using bare-metal stents or bioabsorbable scaffolds. Of the 9,316 patients enrolled in the registry across 2003– 2023, 8,785 were in the 2014–2023 source cohort. Patients missing modeled covariates (n=2,458) or, among the 6,327 with complete covariates, missing/invalid recorded last follow-up date (n=649) were excluded from outcome analyses. The resulting cohort comprised 5,678 patients from 33 centers. Twenty-four had a valid last follow-up date equal to the index date and were retained (Figure 1).

**Figure 1.**
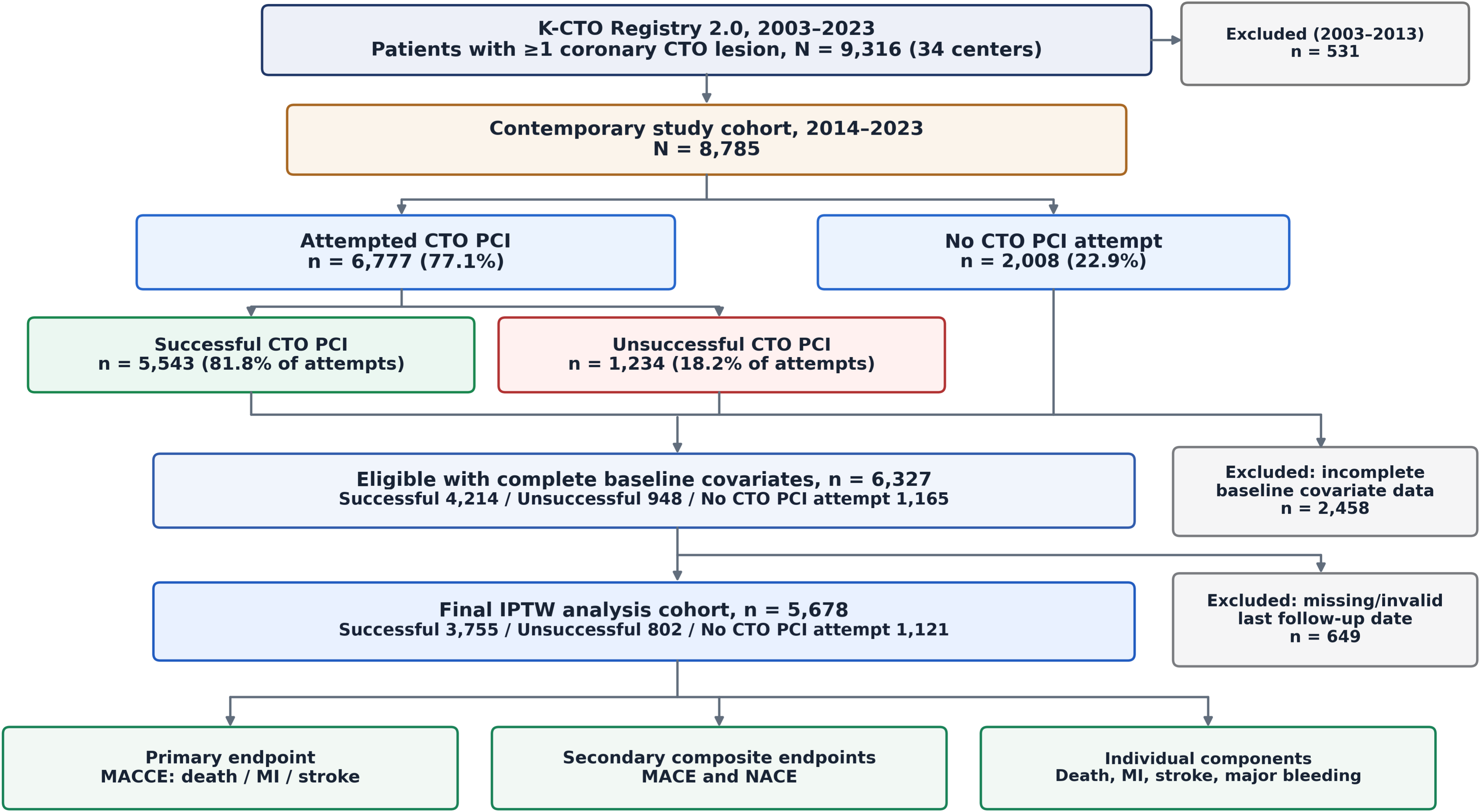
Cohort flow. Of 8,785 source-cohort patients, 2,458 lacked complete covariates and 649 had no valid last follow-up date; 5,678 patients from 33 centers entered weighting. Valid same-day records were retained.

Investigators collected clinical, medication, follow-up, angiographic, and procedural data from records and procedural images using a standardized case report form. Telephone follow-up was used after missed visits.

Korea University Anam Hospital (IRB No. 2018AN0138) and participating center review boards approved the study and waived consent for this retrospective analysis of de-identified data. The study followed the Declaration of Helsinki.

### Definition and study groups

CTO was complete epicardial coronary occlusion in a vessel ≥2.5 mm for ≥3 months, or by characteristic angiography (blunt stump and collateral filling) when duration was uncertain.^23^ Collaterals were graded by Rentrop. CTO PCI required a guidewire crossing attempt; success required residual stenosis <20% and Thrombolysis in Myocardial Infarction (TIMI) grade 3 flow.^23^

Pathways were successful CTO PCI, unsuccessful CTO PCI, and no CTO PCI attempt at the index management episode. Follow-up in the outcome curves is expressed in years after index angiography (Figure 2). The interval between angiography and any staged CTO PCI was not characterized in this analysis. The no-attempt group could undergo non-CTO PCI and was not assigned protocolized optimal medical therapy (OMT); selection and other or hybrid strategies were not uniformly documented. Tables 1–4 describe the source cohort or attempted-PCI subset; adjusted outcomes use the analytic cohort.

**Figure 2.**
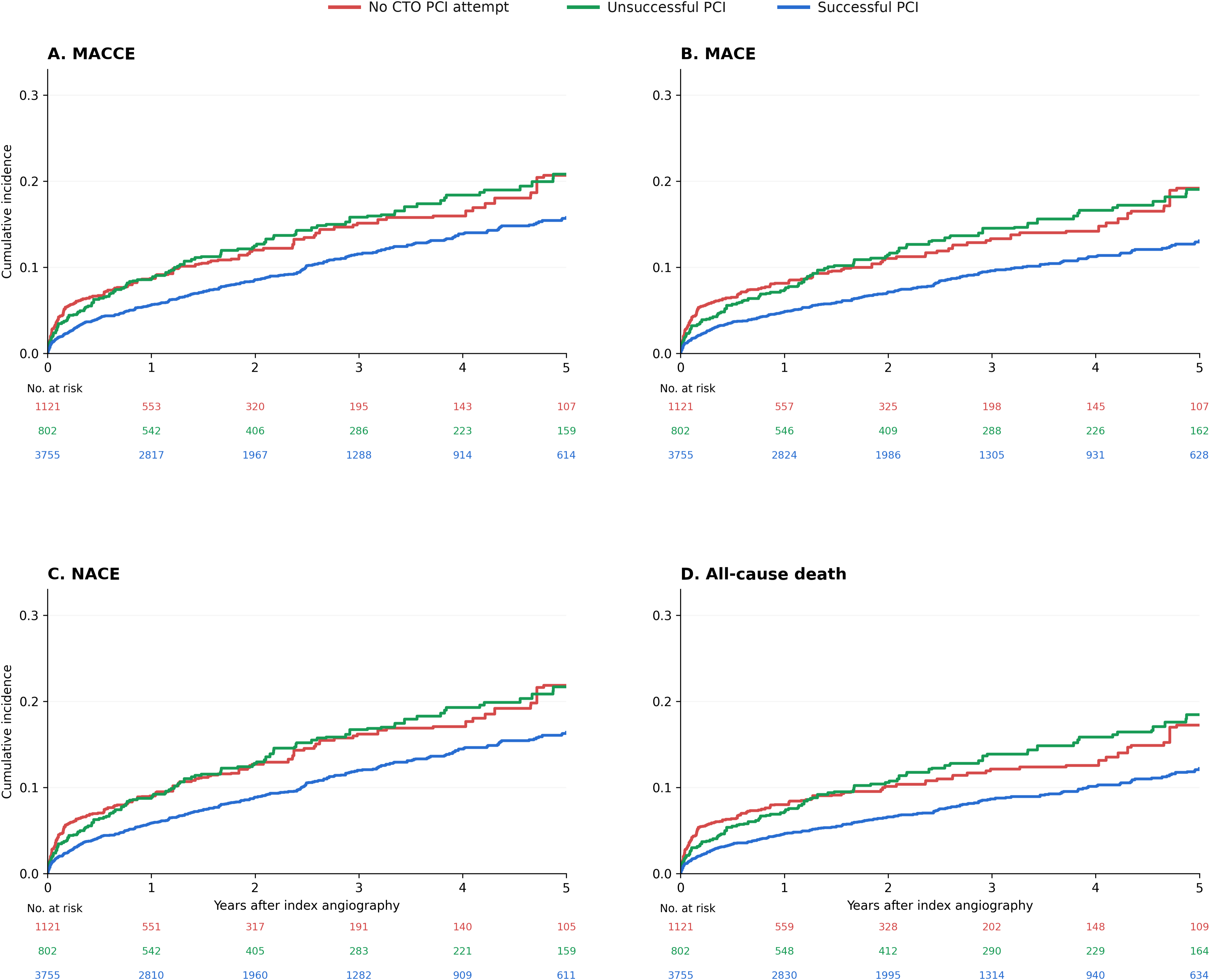
IPTW-weighted Kaplan–Meier cumulative incidence for (A) MACCE, (B) MACE, (C) NACE, and (D) all-cause death. Composites exclude revascularization; numbers at risk are unweighted.

**Table 1.**
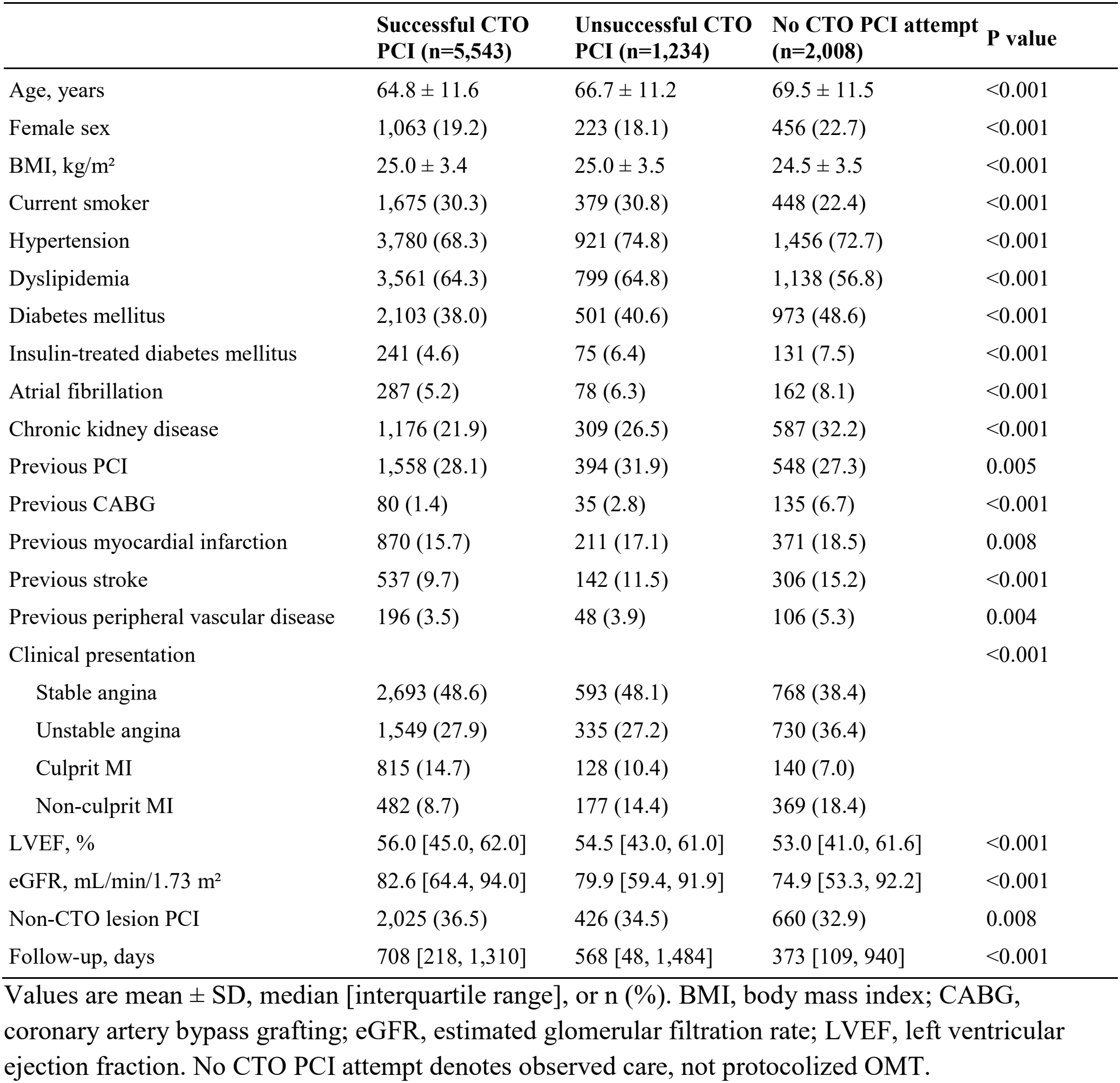
Baseline characteristics of the source registry cohort (n=8,785)

**Table 2.** Coronary lesion characteristics of the source registry cohort (n=8,785)

|  | **Successful CTO PCI (n=5,543)** | **Unsuccessful CTO PCI (n=1,234)** | **No CTO PCI attempt (n=2,008)** | **P value** |
|---|---|---|---|---|
| Number of diseased vessels |  |  |  | <0.001 |
| 1 | 1,575 (28.4) | 274 (22.2) | 623 (31.0) |  |
| 2 | 1,795 (32.4) | 396 (32.1) | 488 (24.3) |  |
| 3 | 2,173 (39.2) | 564 (45.7) | 897 (44.7) |  |
| Number of CTO vessels |  |  |  | <0.001 |
| 1 | 4,736 (85.4) | 1,064 (86.2) | 1,601 (79.7) |  |
| 2 | 763 (13.8) | 153 (12.4) | 345 (17.2) |  |
| 3 | 44 (0.8) | 17 (1.4) | 62 (3.1) |  |
| CTO vessel |  |  |  | <0.001 |
| LAD/LM | 2,227 (40.2) | 360 (29.2) | 528 (26.3) |  |
| LCX | 954 (17.2) | 271 (22.0) | 557 (27.7) |  |
| RCA | 2,362 (42.6) | 603 (48.9) | 923 (46.0) |  |
| CTO segment |  |  |  | <0.001 |
| Proximal | 2,688 (48.5) | 581 (47.1) | 904 (45.0) |  |
| Mid | 1,867 (33.7) | 394 (31.9) | 636 (31.7) |  |
| Distal | 988 (17.8) | 259 (21.0) | 468 (23.3) |  |
| Ostial LAD/LM CTO | 787 (14.2) | 153 (12.4) | 382 (19.0) | <0.001 |
| ISR CTO | 547 (9.9) | 109 (8.8) | 115 (5.7) | <0.001 |
| Number of donor vessels |  |  |  | <0.001 |
| 0 | 92 (1.7) | 30 (2.4) | 132 (6.6) |  |
| 1 | 5,143 (92.8) | 1,153 (93.4) | 1,745 (86.9) |  |
| 2 | 303 (5.5) | 50 (4.1) | 129 (6.4) |  |
| 3 | 5 (0.1) | 1 (0.1) | 2 (0.1) |  |
| Donor vessel origin |  |  |  |  |
| LAD | 2,455 (44.3) | 542 (43.9) | 866 (43.1) | 0.645 |
| LCX | 1,121 (20.2) | 299 (24.2) | 399 (19.9) | 0.004 |
| RCA | 2,147 (38.7) | 431 (34.9) | 723 (36.0) | 0.029 |
| Rentrop grade |  |  |  | <0.001 |
| 0 | 744 (13.7) | 116 (9.7) | 186 (11.8) |  |
| 1 | 1,429 (26.3) | 393 (32.9) | 351 (22.3) |  |
| 2 | 1,751 (32.3) | 435 (36.4) | 501 (31.8) |  |
| 3 | 1,504 (27.7) | 252 (21.1) | 538 (34.1) |  |
| Missing | 115 (2.1) | 38 (3.1) | 432 (21.5) |  |
| J-CTO score |  |  |  | <0.001 |
| 0 | 892 (16.4) | 95 (7.9) | 253 (13.2) |  |
| 1 | 1,947 (35.7) | 223 (18.6) | 383 (20.0) |  |
| 2 | 1,580 (29.0) | 469 (39.1) | 583 (30.4) |  |
| ≥3 | 1,033 (18.9) | 412 (34.4) | 700 (36.5) |  |
| J-CTO component |  |  |  |  |
| Blunt stump | 1,839 (33.7) | 524 (43.7) | 816 (42.6) | <0.001 |
| Heavy calcification | 1,980 (36.3) | 718 (59.9) | 985 (51.4) | <0.001 |
| Severe tortuosity | 1,045 (19.2) | 332 (27.7) | 610 (31.8) | <0.001 |
| Length ≥20 mm | 3,407 (62.5) | 833 (69.5) | 1,234 (64.4) | <0.001 |
| Retry lesion | 328 (6.0) | 101 (8.4) | 17 (0.9) | <0.001 |
| Non-CTO lesion PCI | 2,025 (36.5) | 426 (34.5) | 660 (32.9) | 0.008 |

Values are n (%) using nonmissing denominators. Rentrop missingness is shown separately and excluded from its P value. ISR, in-stent restenosis; J-CTO, Japanese Chronic Total Occlusion; LAD, left anterior descending; LCX, left circumflex; LM, left main; RCA, right coronary artery.

**Table 3.** Procedural characteristics among attempted CTO PCI cases in the source cohort (n=6,777)

|  | **Successful CTO PCI<br>(n=5,543)** | **Unsuccessful CTO PCI<br>(n=1,234)** | **P value** |
|---|---|---|---|
| IVUS use during PCI | 2,235 (40.4) | 166 (14.1) | <0.001 |
| Approach direction |  |  | <0.001 |
| Antegrade | 4,879 (88.0) | 1,050 (85.1) |  |
| Both | 214 (3.9) | 101 (8.2) |  |
| Retrograde | 450 (8.1) | 83 (6.7) |  |
| Wiring techniques |  |  |  |
| AWE | 4,626 (89.2) | 918 (89.9) | 0.517 |
| ADR | 79 (1.5) | 20 (2.0) | 0.379 |
| RWE | 327 (6.3) | 107 (10.5) | <0.001 |
| Reverse CART | 136 (2.6) | 5 (0.5) | <0.001 |
| CART | 26 (0.5) | 5 (0.5) | 1.000 |
| Lesion treatment |  |  |  |
| DCB | 324 (5.8) | 7 (0.6) | <0.001 |
| POBA | 803 (14.5) | 79 (6.8) | <0.001 |
| Stenting | 5,078 (91.7) | 29 (2.5) | <0.001 |
| Fluoroscopy time, min | 38.0 [24.0, 60.0] | 37.1 [25.0, 60.0] | 0.864 |
| Contrast volume, mL | 250.0 [160.0, 330.0] | 250.0 [175.0, 350.0] | 0.010 |

Values are n (%) of nonmissing records or median [interquartile range]. ADR, antegrade dissection and re-entry; AWE, antegrade wire escalation; CART, controlled antegrade and retrograde subintimal tracking; DCB, drug-coated balloon; IVUS, intravascular ultrasound; POBA, plain old balloon angioplasty; RWE, retrograde wire escalation.

**Table 4.** Factors associated with unsuccessful CTO PCI among attempted cases in the source cohort.

| **Predictor** | **Odds ratio (95% CI)** | **P value** |
|---|---|---|
| Age, per 10 years | 1.11 (1.04–1.18) | 0.001 |
| Chronic kidney disease | 1.12 (0.95–1.31) | 0.184 |
| Prior CABG | 1.48 (0.91–2.34) | 0.101 |
| J-CTO score, per 1 point | 1.30 (1.19–1.42) | <0.001 |
| Heavy calcification | 1.79 (1.51–2.13) | <0.001 |
| Severe tortuosity | 0.95 (0.79–1.15) | 0.596 |
| In-stent restenosis CTO | 0.84 (0.66–1.06) | 0.147 |
| LAD/LM CTO | 0.63 (0.54–0.72) | <0.001 |
| Rentrop grade 3 collateral | 0.61 (0.52–0.72) | <0.001 |

Multivariable logistic regression with unsuccessful CTO PCI as the outcome. J-CTO score and two constituent lesion features (heavy calcification and severe tortuosity) are entered together; estimates are conditional on the other covariates shown. CABG, coronary artery bypass grafting; LAD, left anterior descending; LM, left main.

### Study endpoints

MACCE was the first all-cause death, MI, or stroke. Secondary composites were MACE (all-cause death or MI) and NACE (MACCE or TIMI major bleeding).^24^ Components were examined separately. Unlike the original registry composites,^23^ none included revascularization, reducing dependence on physician-directed intervention. Clinical event definitions are reported as recorded in the registry; standard endpoint terminology is described elsewhere.^25^ MI was identified using the registry variable, which included recorded spontaneous MI and stent thrombosis.

### Exploratory negative-control outcome

The post hoc candidate negative-control outcome was noncardiovascular death (NCVdeath). Its interpretation assumes the observed pathways do not influence NCVdeath through a causal mechanism.^26^ Cardiovascular death and NCVdeath were mutually exclusive. An exploratory composite of cardiovascular death, MI, or stroke did not share event types with the negative control and did not replace MACCE.

### Statistical analysis

Continuous data are means ± SD or medians [interquartile range]; categorical data are n (%). Comparisons used analysis of variance, Kruskal–Wallis, or chi-square tests, as appropriate. Multinomial inverse probability of treatment weighting (IPTW) used propensity scores from logistic regression fit in the 5,678 eligible patients.^27^

The propensity model included age, sex, body mass index, current smoking, hypertension, diabetes, chronic kidney disease, atrial fibrillation, prior MI, PCI, CABG, stroke, peripheral artery disease, clinical presentation, left ventricular ejection fraction, CTO vessel, proximal segment, in-stent restenosis CTO, donor vessel, collateral status, recorded non-CTO PCI, and J-CTO score.

Stabilized weights were truncated at the 1st and 99th percentiles. Balance was assessed by maximum pairwise absolute standardized mean difference (SMD; reference threshold, 0.10).^27^

Composite events were timed to the earliest qualifying component within recorded follow-up; otherwise the recorded last follow-up date was used for censoring. Recorded same-day events were retained. Two-year risk was estimated as one minus the IPTW-weighted Kaplan–Meier survival at 730 days. Weighted Cox models used center-clustered sandwich variance, G/(G−1) correction and t inference (G−1 degrees of freedom; G=33).

All three pairwise comparisons used the common multinomial weighting model. All P values and confidence intervals are nominal; no multiplicity adjustment was applied, including across the three MACCE contrasts. Secondary and component analyses were exploratory. Alternative grouping, restricted mean survival time, and exclusion of index-day records or centers were not evaluated in the final cohort.

Exploratory cause-specific Cox models reused the same cohort, weights, and inference. For each cause-specific model, the competing death type was treated as censoring at death. Weighted Aalen–Johansen estimates gave 2-year cumulative incidences of noncardiovascular and cardiovascular death with the other cause as a competing event.

Analyses used Python (NumPy, SciPy, and scikit-learn).

## Results

### Baseline patient characteristics

Of 8,785 patients, 5,543 (63.1%) had successful PCI, 1,234 (14.0%) had unsuccessful PCI, and 2,008 (22.9%) had no CTO PCI attempt. PCI was attempted in 6,777 patients (77.1%). Analytic cohort retention was 67.7% (3,755/5,543), 65.0% (802/1,234), and 55.8% (1,121/2,008), respectively (Figure 1 and Supplemental Table 6).

Patients without an attempt were oldest, had more comorbidities and lower ejection fractions, and more often presented with MI and a nonculprit CTO. One-third (32.9%) underwent non-CTO PCI (Table 1).

### Angiographic and lesion characteristics

Multivessel CTO was most common without an attempt. LAD/LM CTO was more common with successful PCI, whereas J-CTO score ≥3 was more frequent with unsuccessful PCI or no attempt (Table 2).

### Procedural characteristics

Procedural success was 81.8%. Antegrade-only PCI predominated; approaches with a retrograde component accounted for 12.0% of successful and 14.9% of unsuccessful cases. Intravascular ultrasound was used more frequently in successful cases (Table 3). In the descriptive multivariable model, older age, higher J-CTO score, and heavy calcification were associated with higher odds of unsuccessful PCI; LAD/LM CTO and Rentrop grade 3 collaterals were associated with lower odds (Table 4).

### Adjusted clinical outcomes

After IPTW, the maximum SMD was 0.106 for culprit-CTO presentation; others were <0.10. Effective sample size was 5,014. There were 660 MACCE, 575 MACE, 683 NACE, and 532 deaths over available follow-up. Weighted 2-year incidences for successful, unsuccessful, and no attempted CTO PCI were 8.6%, 12.5%, and 12.0% for MACCE; 7.1%, 11.5%, and 11.0% for MACE; 8.9%, 12.8%, and 12.7% for NACE; and 6.6%, 10.6%, and 10.1% for death (Figure 2; Supplemental Figure 1 and Supplemental Tables 1 and 3).

The estimated MACCE hazard was lower after successful PCI versus no attempt (HR, 0.70; 95% CI, 0.51–0.96; P=0.029) and versus unsuccessful PCI (HR, 0.70; 95% CI, 0.49–0.99; P=0.046); unsuccessful PCI versus no attempt gave HR 1.01 (95% CI, 0.59–1.73; P=0.981). For successful PCI versus no attempt, HRs were 0.63 (95% CI, 0.44–0.91; P=0.015) for MACE; 0.69 (95% CI, 0.49–0.96; P=0.030) for NACE; and 0.63 (95% CI, 0.44–0.91; P=0.015) for death. For unsuccessful PCI versus no attempt, neither MACE nor NACE clearly differed. Estimates for MI, stroke, and major bleeding were imprecise (Figure 3; Supplemental Figure 2 and Supplemental Table 2).

**Figure 3.**
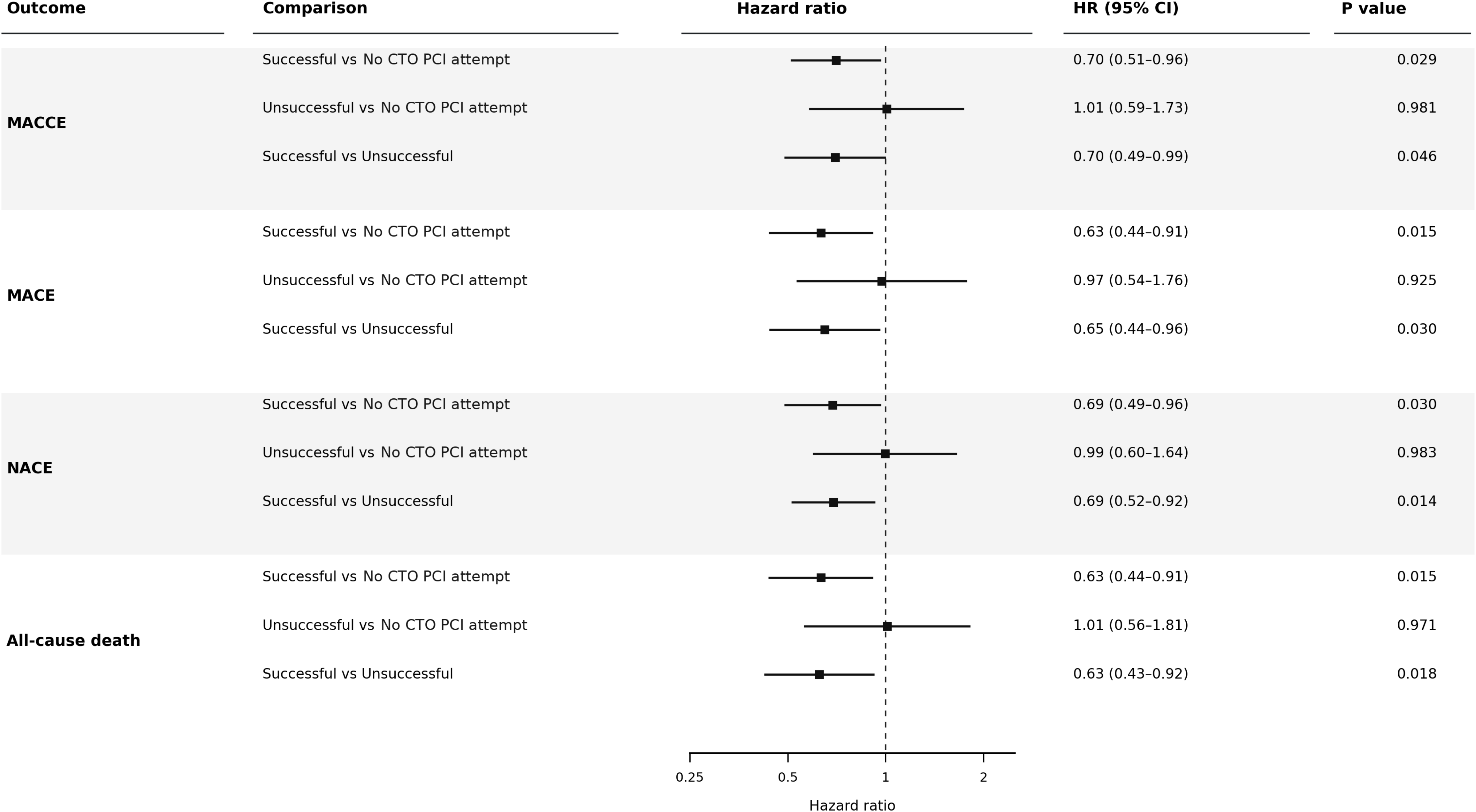
IPTW-weighted Cox HRs and center-clustered 95% CIs for MACCE, MACE, NACE, and all-cause death, by pathway contrast. Confidence intervals are nominal; estimates are observational.

### Exploratory negative-control and cardiovascular composite analyses

There were 338 noncardiovascular and 194 cardiovascular deaths (532 total), with no discrepancies in cause-of-death flags. For NCVdeath, HRs were 0.64 (95% CI, 0.46–0.90; P=0.012) for successful versus unsuccessful PCI, 0.90 (95% CI, 0.45–1.78; P=0.748) for successful PCI versus no attempt, and 1.40 (95% CI, 0.64–3.05; P=0.386) for unsuccessful PCI versus no attempt. Corresponding 2-year cumulative incidences by pathway (successful, unsuccessful, no attempt) were 4.3%, 6.6%, and 4.8% (Supplemental Tables 4–5; Supplemental Figure 3).

For cardiovascular death, MI, or stroke (341 events), HRs were 0.58 (95% CI, 0.42–0.79; P=0.001) for successful PCI versus no attempt, 0.75 (95% CI, 0.45–1.25; P=0.261) for successful versus unsuccessful PCI, and 0.77 (95% CI, 0.45–1.31; P=0.320) for unsuccessful PCI versus no attempt (Supplemental Table 4; Supplemental Figure 3).

## Discussion

Among patients with complete modeled covariates and valid follow-up, successful PCI was associated with lower adjusted MACCE, MACE, and NACE hazards than either other pathway. Among individual components, the association was clearest for all-cause death. The estimate for MACCE after unsuccessful PCI versus no CTO PCI attempt was near unity, but its confidence interval permits clinically important differences in either direction.

Age, comorbidity, presentation, anatomy, and suitability for intervention differed among pathways. Inclusion of acute presentations and non-CTO PCI makes the no-attempt group unlike the protocolized OMT arm of an elective CTO trial.^8–15^ IPTW improved measured covariate balance but cannot remove unmeasured confounding.^27^ Procedural success is determined after treatment selection and reflects patient, lesion, operator and procedural factors; these pathway comparisons do not estimate an intention-to-treat effect.

Lower noncardiovascular mortality after successful versus unsuccessful PCI suggests residual selection or other unmeasured prognostic differences, but does not establish the presence or magnitude of bias.^26^ MACCE includes these deaths, so the two outcomes are not independent. The cardiovascular composite shared no event type with the negative control and its successful-versus-unsuccessful estimate was imprecise and did not resolve the extent to which adjustment removed selection bias.

Technique use may reflect case selection, era, coding, and operator practice. Intravascular ultrasound may have been used after crossing for optimization, so its association with success is not evidence that it independently improved success. No effect modification by calendar era, center practice, or operator experience, or effects of individual devices or strategies, were assessed. The Table 4 model included J-CTO score and constituent lesion characteristics together, so their coefficients describe conditional rather than independent mechanistic contributions.

CTO decisions should consider symptoms, territory and ischemia, clinical context, likelihood of success, and patient preferences. The association with survival does not justify routine CTO PCI for mortality prevention.

### Study Limitations

This retrospective study was not randomized, and procedural success was defined after treatment. The no-attempt group was not protocolized and may include other or hybrid care. Time from angiography to pathway classification was not characterized; if classification used a later procedure, follow-up before that procedure may produce time-related bias. Timing of non-CTO PCI relative to index CTO management was not characterized; adjustment for concomitant or later treatment could alter interpretation. Complete-case and follow-up exclusions differed by pathway, and follow-up date missingness was concentrated in one center. Differential censoring could also bias estimates.

Symptoms, ischemia, viability, frailty, candidacy, calendar era, experience, and treatment preferences were incompletely measured; culprit-CTO presentation remained mildly imbalanced (SMD 0.106). Event dates were abstracted retrospectively. Four stroke and two major bleeding records dated after last follow-up were not counted. For individual nonfatal outcomes, one minus Kaplan–Meier survival does not account for competing death and should not be interpreted as observed absolute risk.

Endpoints and cause of death were not centrally adjudicated. The negative-control assumption may be violated by procedural complications, later care, or cause misclassification. Composite definitions differ from the original registry and CTO-ARC definitions,^22,23^ and inference was not adjusted for multiplicity. Our findings may not generalize to other health systems.

## Conclusions

In the weighted cohort, successful CTO PCI was associated with lower MACCE hazard than unsuccessful CTO PCI or no CTO PCI attempt. The unsuccessful-versus-no-attempt estimate was imprecise. The exploratory negative-control association raises concern for residual selection. These estimates describe prognosis across observed management pathways, not the causal effect of attempting PCI.

## Data Availability

The data underlying the findings of this study are not publicly available due to patient privacy and institutional data-sharing restrictions. De-identified data may be made available from the corresponding author upon reasonable request, subject to approval by the K-CTO Registry investigators and applicable ethical requirements.

## Abbreviation list

CABG: coronary artery bypass grafting
CI: confidence interval
CTO: chronic total occlusion
HR: hazard ratio
IPTW: inverse probability of treatment weighting
MACE: major adverse cardiac events
MACCE: major adverse cardiac and cerebrovascular events
MI: myocardial infarction
NACE: net adverse clinical events
PCI: percutaneous coronary intervention

## Acknowledgements

We thank participating centers, investigators, and the K-CTO Club. ChatGPT (OpenAI) assisted with language editing, manuscript organization, and code-assisted layout and labeling of illustrations. The authors reviewed the output and take responsibility for the manuscript. Figure editing did not change the underlying data.

## References

1. Fefer P, Knudtson ML, Cheema AN, et al. Current perspectives on coronary chronic total occlusions: the Canadian Multicenter Chronic Total Occlusions Registry. J Am Coll Cardiol. 2012;59:991–997.

2. Tsai TT, Stanislawski MA, Shunk KA, et al. Contemporary incidence, management, and long-term outcomes of percutaneous coronary interventions for chronic coronary artery total occlusions: insights from the VA CART Program. J Am Coll Cardiol Intv. 2017;10:866–875.

3. Azzalini L, Karmpaliotis D, Santiago R, et al. Contemporary issues in chronic total occlusion percutaneous coronary intervention. J Am Coll Cardiol Intv. 2022;15:1–21.

4. Galassi AR, Werner GS, Boukhris M, et al. Percutaneous recanalisation of chronic total occlusions: 2019 consensus document from the EuroCTO Club. EuroIntervention. 2019;15:198–208.

5. Di Mario C, Mashayekhi KA, Garbo R, Pyxaras SA, Ciardetti N, Werner GS. Recanalisation of coronary chronic total occlusions. EuroIntervention. 2022;18:535–561.

6. Hong SJ, Kim BK, Cho I, et al. Effect of coronary CTA on chronic total occlusion percutaneous coronary intervention: a randomized trial. J Am Coll Cardiol Img. 2021;14:1993–2004.

7. Tajti P, Karmpaliotis D, Alaswad K, et al. The hybrid approach to chronic total occlusion percutaneous coronary intervention: update from the PROGRESS CTO Registry. J Am Coll Cardiol Intv. 2018;11:1325–1335.

8. Kucukseymen S, Iannaccone M, Grantham JA, et al. Association of successful percutaneous revascularization of chronic total occlusions with quality of life: a systematic review and meta-analysis. JAMA Netw Open. 2023;6:e2324522.

9. Werner GS, Martin-Yuste V, Hildick-Smith D, et al. A randomized multicentre trial to compare revascularization with optimal medical therapy for the treatment of chronic total coronary occlusions. Eur Heart J. 2018;39:2484–2493.

10. Lee SW, Lee PH, Ahn JM, et al. Randomized trial evaluating percutaneous coronary intervention for the treatment of chronic total occlusion. Circulation. 2019;139:1674–1683.

11. Henriques JP, Hoebers LP, Råmunddal T, et al. Percutaneous intervention for concurrent chronic total occlusions in patients with STEMI: the EXPLORE Trial. J Am Coll Cardiol. 2016;68:1622–1632.

12. Obedinskiy AA, Kretov EI, Boukhris M, et al. The IMPACTOR-CTO Trial. J Am Coll Cardiol Intv. 2018;11:1309–1311.

13. Werner GS, Hildick-Smith D, Martin Yuste V, et al. Three-year outcomes of A Randomized Multicentre Trial Comparing Revascularization and Optimal Medical Therapy for Chronic Coronary Occlusions. EuroIntervention. 2023;19:571–579.

14. Bangalore S, Mancini GBJ, Leipsic J, et al. Invasive vs conservative management of patients with chronic total occlusion: results from the ISCHEMIA trial. J Am Coll Cardiol. 2025;85:1335–1349.

15. Werner GS, Kim JH, Hildick-Smith D, et al. Quality of life after percutaneous coronary intervention or medical therapy for chronic total coronary occlusions: EUROCTO and DECISION-CTO meta-analysis. J Am Coll Cardiol. 2026;88:24–37. doi:10.1016/j.jacc.2026.02.5099.

16. Vadalà G, Galassi AR, Werner GS, et al. Contemporary outcomes of chronic total occlusion percutaneous coronary intervention in Europe: the ERCTO registry. EuroIntervention. 2024;20:e185–e197.

17. Sapontis J, Salisbury AC, Yeh RW, et al. Early procedural and health status outcomes after chronic total occlusion angioplasty: a report from the OPEN-CTO Registry. J Am Coll Cardiol Intv. 2017;10:1523–1534.

18. Brilakis ES, Banerjee S, Karmpaliotis D, et al. Procedural outcomes of chronic total occlusion percutaneous coronary intervention: a report from the NCDR. J Am Coll Cardiol Intv. 2015;8:245–253.

19. Schumacher SP, Stuijfzand WJ, de Winter RW, et al. Ischemic burden reduction and long-term clinical outcomes after chronic total occlusion percutaneous coronary intervention. J Am Coll Cardiol Intv. 2021;14:1407–1418.

20. Galassi AR, Boukhris M, Toma A, et al. Percutaneous coronary intervention of chronic total occlusions in patients with low left ventricular ejection fraction. J Am Coll Cardiol Intv. 2017;10:2158–2170.

21. Kook H, Yang JH, Cho JY, et al. Differential clinical impact of chronic total occlusion revascularization based on left ventricular systolic function. Clin Res Cardiol. 2021;110:237–248.

22. Ybarra LF, Rinfret S, Brilakis ES, et al. Definitions and clinical trial design principles for coronary artery chronic total occlusion therapies: CTO-ARC consensus recommendations. Circulation. 2021;143:479–500.

23. Cha JJ, Lee Y, Kim DE, et al. Contemporary clinical practices in Korean patients with coronary chronic total occlusion: results from the K-CTO nationwide retrospective registry. Korean Circ J. 2027;57:e4. doi:10.4070/kcj.2025.0412.

24. Rao AK, Pratt C, Berke A, et al. Thrombolysis in Myocardial Infarction Trial, phase I: hemorrhagic manifestations and changes in plasma fibrinogen and the fibrinolytic system in patients treated with recombinant tissue plasminogen activator and streptokinase. J Am Coll Cardiol. 1988;11:1–11.

25. Hicks KA, Mahaffey KW, Mehran R, et al. 2017 cardiovascular and stroke endpoint definitions for clinical trials. J Am Coll Cardiol. 2018;71:1021–1034.

26. Lipsitch M, Tchetgen Tchetgen E, Cohen T. Negative controls: a tool for detecting confounding and bias in observational studies. Epidemiology. 2010;21:383–388. doi:10.1097/EDE.0b013e3181d61eeb.

27. Austin PC, Stuart EA. Moving towards best practice when using inverse probability of treatment weighting using the propensity score to estimate causal treatment effects in observational studies. Stat Med. 2015;34:3661–3679.

